# First-in-human clinical trial of WTX-330, a tumor-activated IL-12 molecule, in patients with advanced solid tumors

**DOI:** 10.64898/2026.12.17.26369409

**Authors:** Devalingam Mahalingam, Mateusz Opyrchal, Jason J. Luke, Christos Fountzilas, Ildefonso Ismael Rodriguez-Rivera, Mehmet A. Bilen, Kulandayan K. Subramanian, Kristin Morris, Saero Park, Matt Chapman-Rounds, Randi Isaacs, Sameer S. Chopra, Justin C. Moser

**Author notes:** Indicates corresponding author: Sameer S. Chopra MD PhD, Vice President and Head, Clinical Development, Werewolf Therapeutics Inc.

## Abstract

Interleukin-12 is a potent proinflammatory cytokine whose development as an anticancer therapy was impeded by severe toxicities. Here we conducted a Phase 1 dose escalation and expansion study of WTX-330, a tumor-activated recombinant human IL-12 (rhIL-12) prodrug, in patients with relapsed/refractory, advanced or metastatic solid tumors. The primary objectives were safety/tolerability, recommended dose (Part 1) and clinical response (Part 2). Secondary objectives included pharmacokinetics (PK), pharmacodynamics (PD) and immunogenicity. Twenty-five patients received 0.016-0.032 mg/kg WTX-330 intravenously every two weeks. WTX-330 had a manageable safety profile associated primarily with Grade 1-2 treatment-related adverse events, most frequently cytokine release syndrome (64% of patients). When dosed at 0.024 mg/kg, WTX-330 had 22-fold greater plasma exposure than rhIL-12 historically, but with 5-fold less exposure of active cytokine. On-treatment tumor biopsies showed increased expression of IL-12/STAT4-regulated genes, improved CD8+ T cell infiltration and PD-L1 upregulation. Among 18 response evaluable patients, one patient had a confirmed partial response and five had a best overall response of stable disease. We conclude that WTX-330 produces IL-12-mediated immune activation in tumors but with low systemic exposure of active cytokine, resulting in evidence of antitumor efficacy with markedly improved tolerability compared to conventional rhIL-12 therapy.

ClinicalTrials.gov registration: NCT05678998

## Introduction

Cytokines are small, secreted proteins that act as chemical messengers to regulate immune responses and inflammation^1^. Although multiple recombinant cytokines have been shown to have antitumor activity in patients, their intravenous administration frequently causes systemic immune activation and severe dose-limiting toxicities^2^. Selective targeting of tumors with cytokine therapies is challenged by expression of identical receptors on tumor-reactive and on normal tissue-resident immune cells^1^. Recombinant cytokines also have short half-lives in circulation, necessitating frequent, supraphysiological doses to achieve efficacious tumor exposures^1,2^. Due to poor pharmaceutical properties and narrow therapeutic indices, only two recombinant cytokines (i.e., interleukin-2, interferon alpha-2b) have been approved as systemically administered anticancer therapies. It is postulated that advances in protein engineering could be leveraged to try to address the shortcomings of cytokines as medicines, potentially improving their utility for cancer immunotherapy^3^.

Interleukin-12 (IL-12) is a 70 kilodalton (kDa) heterodimeric cytokine whose antitumor activity results from proinflammatory effects on CD4+ T cells, CD8+ T cells, NK cells and potentially other immune cells^4,5^. Binding of IL-12 to its receptors triggers a signal transduction cascade that causes nuclear translocation of STAT4 proteins, which regulate expression of genes required for cell-mediated immunity^6^. For example, IL-12 signaling activity increases expression of *GZMB* (encoding granzyme B, a serine esterase) and *PRF1* (encoding perforin 1, a pore-forming protein), thereby enhancing NK and CD8+ T cell cytotoxicity^7^. IL-12 also stimulates clonal expansion of naïve CD8+ T cells and promotes differentiation of effector and memory T cells and CD4+ T helper type 1 (Th1) cells^8–10^. Th1 cells produce interferon-γ, which can augment antitumor activity through direct cytotoxic/cytostatic effects on tumor cells, by reprogramming immunosuppressive cells such as tumor-associated macrophages and myeloid-derived suppressor cells, and by increasing expression of genes encoding chemokines and major histocompatibility complex (MHC) I/II proteins^2,11^.

Given these potentially beneficial mechanisms, recombinant IL-12 was previously intensively investigated as an anticancer therapy. In mice, systemic administration of recombinant murine IL-12 improved survival and/or caused regression of B16F10 melanomas, M5076 sarcomas and RENCA renal cell adenocarcinomas^12–14^. However, these effects failed to translate to human subjects with cancer, likely due to dose-limiting toxicities from high systemic interferon-γ exposure^15,16^. Although different dosing schedules and routes of administration were investigated to reduce rhIL-12 toxicity, antitumor activity at tolerable exposures remained modest, and clinical development for solid tumors was ultimately discontinued^17–19^.

More recently, the widespread use of immune checkpoint inhibitors for treatment of solid tumors has renewed interest in cytokines as a complementary strategy to further stimulate antitumor immunity. Modern approaches include intratumoral IL-12 therapies engineered to enhance cytokine exposure and/or retention in tumors as well as systemic IL-12 therapies that incorporate half-life extension mechanisms to improve tumor exposures without the high peak systemic exposures implicated in severe toxicity^20–24^. However, intratumoral agents have had limited success in improving survival of patients with metastatic disease, and half-life extended IL-12 molecules continue to produce systemic toxicities that impede dosing to efficacious exposures^25,26^.

One new strategy to improve the therapeutic index of a systemically administered cytokine is to engineer a prodrug whose activity is “masked” in circulation and in normal tissues and “unmasked” selectively in tumors^27–30^. WTX-330 is a first-in-class INDUKINE™ molecule comprised of a wild type heterodimeric IL-12 linked by novel tumor protease-cleavable peptides to both a half-life extension domain (i.e., albumin-binding nanobody) and to an IL-12-specific inactivation domain (i.e., anti-IL-12 scFv)^27^. WTX-330 was engineered to restrict IL-12 activity to sites of tumor-mediated proteolytic activation. Cleavage of its linkers in the tumor microenvironment releases IL-12 from the half-life extension and inactivation domains, thereby increasing active cytokine exposure at the tumor site. Preclinical data showed that WTX-330 was preferentially activated in syngeneic mouse tumors *in vivo* as well as in a broad range of dissociated human solid tumors *in vitro*^27–29^. Following systemic administration, murine WTX-330 demonstrated antitumor activity in models of T-cell-inflamed (MC38, CT26), non-T-cell-inflamed (B16-F10), and immune-excluded (EMT-6) tumor microenvironments^27^. Moreover, a WTX-330 analog engineered with non-cleavable linkers had markedly attenuated activity, indicating that linker proteolysis was required for WTX-330 antitumor effects *in vivo*^27^. Mechanistically, WTX-330 treatment caused increased tumor infiltration of cross-presenting dendritic cells, activated NK cells, Th1-skewed CD4+ cells and polyfunctional CD8+ T cells with improved metabolic fitness and decreased exhaustion^27,31^. Here we report the results of a first-in-human Phase 1 study (NCT05678998), which demonstrate that WTX-330 functions as designed in patients with relapsed/refractory, locally advanced or metastatic solid tumors.

## Results

### Study population

This first-in-human study of WTX-330 in adult patients with advanced or metastatic solid tumors was conducted at seven centers in the United States from February 7, 2023, to February 5, 2025. Part 1 was a dose escalation and Part 2 was a dose expansion with two arms (A, B). Arm A enrolled patients with immunotherapy-sensitive tumor indications who had primary or secondary resistance to anti-PD-(L)1 therapy, whereas Arm B enrolled patients with tumors for which anti-PD-(L)1 therapy was not indicated. In Part 1, 19 patients were screened and 11 patients were enrolled and received at least one dose of 0.016 mg/kg (n=3), 0.024 mg/kg (n=3) or 0.032 mg/kg (n=5) WTX-330 intravenously (IV) every two weeks (Q2W; **Supplemental Figure 1**). In Part 2 (dose expansion), 17 patients were screened and 14 patients were enrolled (Arm A, n=5; Arm B, n=9) and received at least one dose of 0.024 mg/kg WTX-330 IV Q2W (**Supplemental Figure 2**).

Baseline demographics and disease characteristics for all 25 enrolled patients are summarized in **Table 1**. The study population had a median age of 64.4 years, was predominantly White (n=21 [84%]), and was equally balanced by sex (n=13 [52%] males and n=12 [48%] females). All patients had an ECOG score of either 0 (n=8 [32%]) or 1 (n=17 [68%]), indicating good performance status. The study enrolled patients with 11 different solid tumor indications, most commonly microsatellite-stable colorectal cancer (MSS CRC; n=9 [36%]), melanoma (n=4 [16%]), pancreatic ductal adenocarcinoma (PDAC; n=3 [12%]), and non-small cell lung cancer (NSCLC; n=2 [8%]). Patients with non-Hodgkin lymphoma were eligible for Part 2 (Arm B) but none were enrolled. Twenty-three (92%) patients had stage IV disease and the remaining two (8%) had non-resectable stage III disease. Sixteen (64%) patients had previously received at least three systemic therapies for advanced or metastatic disease, and 13 (52%) had received at least one prior line of systemic immunotherapy.

**Table 1:** Patient demographics and baseline disease characteristics.

| ***N*=25 patients who received ≥1 dose** |  |  |
|---|---|---|
| **Age (years)** | Mean (SD) | 64.4 (9.4) |
|  | Median | 64.0 |
| **Sex, n (%)** | Female | 12 (48%) |
|  | Male | 13 (52%) |
| **Race, n (%)** | Black or African American | 2 (8%) |
|  | White | 21 (84%) |
|  | Other/unknown | 2 (8%) |
| **Performance status (ECOG), n (%)** | 0 | 8 (32%) |
|  | 1 | 17 (68%) |
| **Tumor types (n, %)** | Colorectal cancer (microsatellite-stable) | 9 (36%) |
|  | Melanoma | 4 (16%) |
|  | Pancreatic ductal adenocarcinoma | 3 (12%) |
|  | Non-small cell lung cancer | 2 (8%) |
|  | Other | 7 (28%) |
| **Stage of disease** | III | 2 (8%) |
|  | IV | 23 (92%) |
| **Prior lines of therapy for advanced/metastatic disease (n, %)** | 0 | 3 (12%) |
|  | 1 | 3 (12%) |
|  | 2 | 3 (12%) |
|  | 3 | 6 (24%) |
|  | ≥4 | 10 (40%) |
| **≥1 prior line of immunotherapy for advanced/metastatic disease (n, %)** |  | 13 (52%) |

### Patient disposition

In Part 1, patients discontinued WTX-330 treatment due to progressive disease (n=7), an adverse event (n=2) or withdrawal of consent (n=2; **Supplemental Figure 1**). Six (54.5%) patients completed the study, defined as completing all protocol-specified visits while receiving treatment and appearing for a safety follow-up visit 30 days after treatment discontinuation or prior to the start of a new cancer regimen (whichever came first). In Part 2, all five (100%) patients in Arm A discontinued treatment due to progressive disease and none (0%) completed the study (**Supplemental Figure 2**). Patients in Arm B discontinued treatment due to progressive disease (n=5), an adverse event (n=2), withdrawal of consent (n=1) or for another reason (n=1), and two (22%) patients completed the study.

### Safety and tolerability

All 25 (100%) patients in the safety analysis set experienced at least one treatment-emergent adverse event (TEAE; **Supplementary Table 1)**. Fourteen (56%) patients experienced a Grade 3 TEAE and two (8%) patients experienced a Grade 4 TEAE per National Cancer Institute-Common Terminology Criteria for Adverse Events (NCI-CTCAE v5.0). Fourteen patients experienced a serious TEAE and four patients died, all secondary to disease progression. All patients in the safety analysis set also experienced at least one TEAE assessed by the treating Investigator as related to WTX-330 (TRAE; **Figure 1, Supplementary Table 2**). TRAEs were primarily mild to moderate in severity (i.e., Grades 1, 2). CRS was the most common TRAE, occurring in 16 (64%) patients, with all events assessed as Grade 1 (i.e., solitary fever) or Grade 2 (i.e., fever plus fluid-responsive hypotension or hypoxemia correctable with low-flow nasal cannula ≤ 6 L/min). In addition, 13 (52%) patients each experienced chills or pyrexia and 11 (44%) patients each had an alanine aminotransferase (ALT) increase, an aspartate aminotransferase (AST) increase or fatigue. Grade 3 TRAEs occurred in 12 (48%) patients and consisted primarily of hematologic abnormalities including a lymphocyte count decrease in 4 (16%) patients, a white blood cell count decrease or anemia in 3 (12%) patients each and a neutrophil count decrease in 2 (8%) patients. In addition, two (8%) patients had a treatment-related Grade 3 AST increase and one patient each had a Grade 3 acute kidney injury, ALT increase, drug induced liver injury, gastritis, mucosal inflammation, PTT prolongation or back pain. Grade 4 TRAEs occurred in three (12%) patients and included a neutrophil count decrease, a febrile neutropenia and a lymphopenia. There were no Grade 5 TRAEs (i.e., treatment-related deaths). Serious adverse events (SAEs) assessed as related to WTX-330 occurred in eight (32%) patients and included CRS in six (24%) and drug-induced liver injury, gastritis or dyspnea in one patient each. TRAEs resulted in WTX-330 treatment modification in six (24%) patients and treatment discontinuation in three (12%) patients. Altogether, adverse events related to WTX-330 were manageable, reversible and similar in character to those described for rhIL-12 therapy^15,16^. Notably, certain toxicities occurring after the first dose of WTX-330 (e.g., CRS, liver function test abnormalities and oral mucositis) did not recur with subsequent doses or were observed to recur with decreased severity.

**Figure 1:**
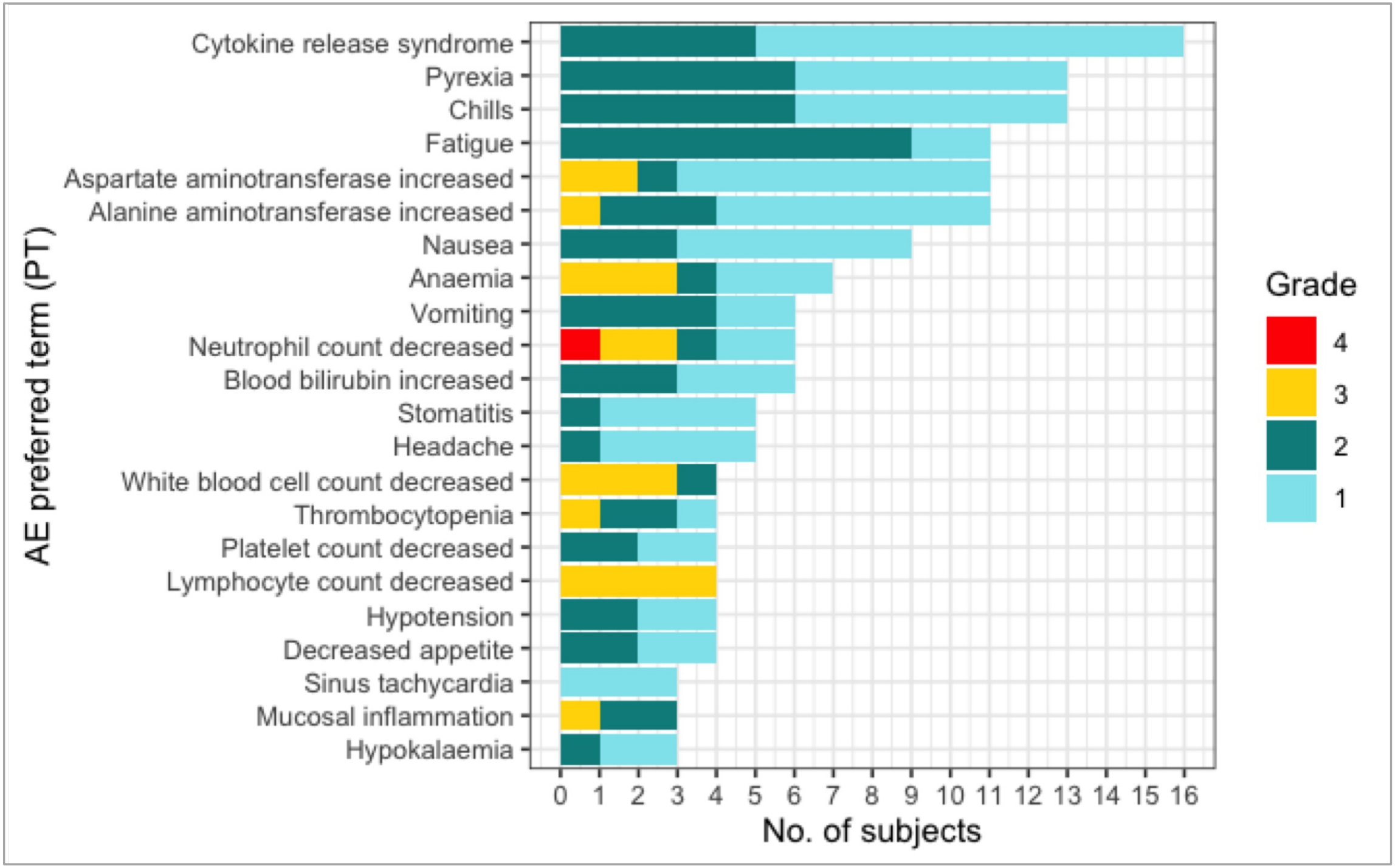
Frequency and severity of treatment-emergent, treatment-related adverse events (TRAEs). Twenty-five patients who received at least one dose of WTX-330 (0.016, 0.024, or 0.032 mg/kg IV) were evaluable for safety. Shown are TRAEs occurring in at least three (12%) patients. Adverse events were counted once per patient, considering only the highest-grade occurrence. Grading was performed per CTCAE version 5.0 except for cytokine release syndrome, which was graded per ASTCT grading criteria^46^.

### Dose selection

The primary endpoint of dose selection was met in Part 1 of the study. The first cohort of patients was treated with 0.016 mg/kg (n=3) and the second with 0.032 mg/kg (n=5). Though 0.016 mg/kg was very well tolerated, four (80%) patients treated with 0.032 mg/kg experienced a Grade 3 TRAE, including a Grade 3 oral mucositis that met dose limiting toxicity (DLT) criteria. The event occurred after the first dose of WTX-330, resolved with supportive care and did not recur through 24 weeks of therapy when the patient ended treatment due to disease progression. In a second patient, related Grade 3 liver function test abnormalities were detected after the fifth dose of WTX-330 (i.e., outside the DLT observation period). The patient discontinued WTX-330 treatment while awaiting resolution of the toxicity. A third patient had a related Grade 3 back pain and the fourth a related Grade 3 lymphocyte count decrease/WBC decrease. Lastly, a fifth patient experienced a related Grade 2 CRS with fever, hypoxemia (O_2_ 88%) and altered mental status after the first dose and withdrew consent. The toxicities occurring in patients treated with 0.032 mg/kg prompted investigation of an intermediate dose level (0.024 mg/kg) in three additional patients. No DLTs were observed and Grade 3 TRAEs were limited to an anemia and a decreased lymphocyte count. One patient with cutaneous melanoma had an objective response to therapy. Based on the balance of safety and clinical activity, 0.024 mg/kg IV Q2W was selected as the recommended dose for Part 2.

### Pharmacokinetics

PK assays were designed to detect levels of WTX-330 (prodrug) and free (active) IL-12 in plasma. After the first dose, WTX-330 showed approximately dose-proportional PK from 0.016 to 0.032 mg/kg (**Figure 2, Supplementary Table 3**). At 0.024 mg/kg, WTX-330 had a maximum plasma concentration (C_max_) of 4.31 ± 2.96 nanomolar (mean, SD) and the average time to reach this concentration (T_max_) was 2.93 ± 4.56 hours. The C_max_ of WTX-330 was approximately 22-fold higher (on a molar basis) than the C_max_ of rhIL-12 when it was administered at its MTD of 0.0005 mg/kg^15^ (**Figure 2**). The WTX-330 elimination half-life (T_1/2_) was 2.71 ± 1.00 days, which was markedly longer than the 5.3-9.6-hour T_1/2_ of rhIL-12. This long T_1/2_ contributed to a high systemic exposure as indicated by an area under the curve from time zero to 14 days (AUC_[0-14d]_) of 12.0 ± 8.46 nanomolar ⋅ days. WTX-330 exposure was generally preserved upon repeat dosing.

**Figure 2:**
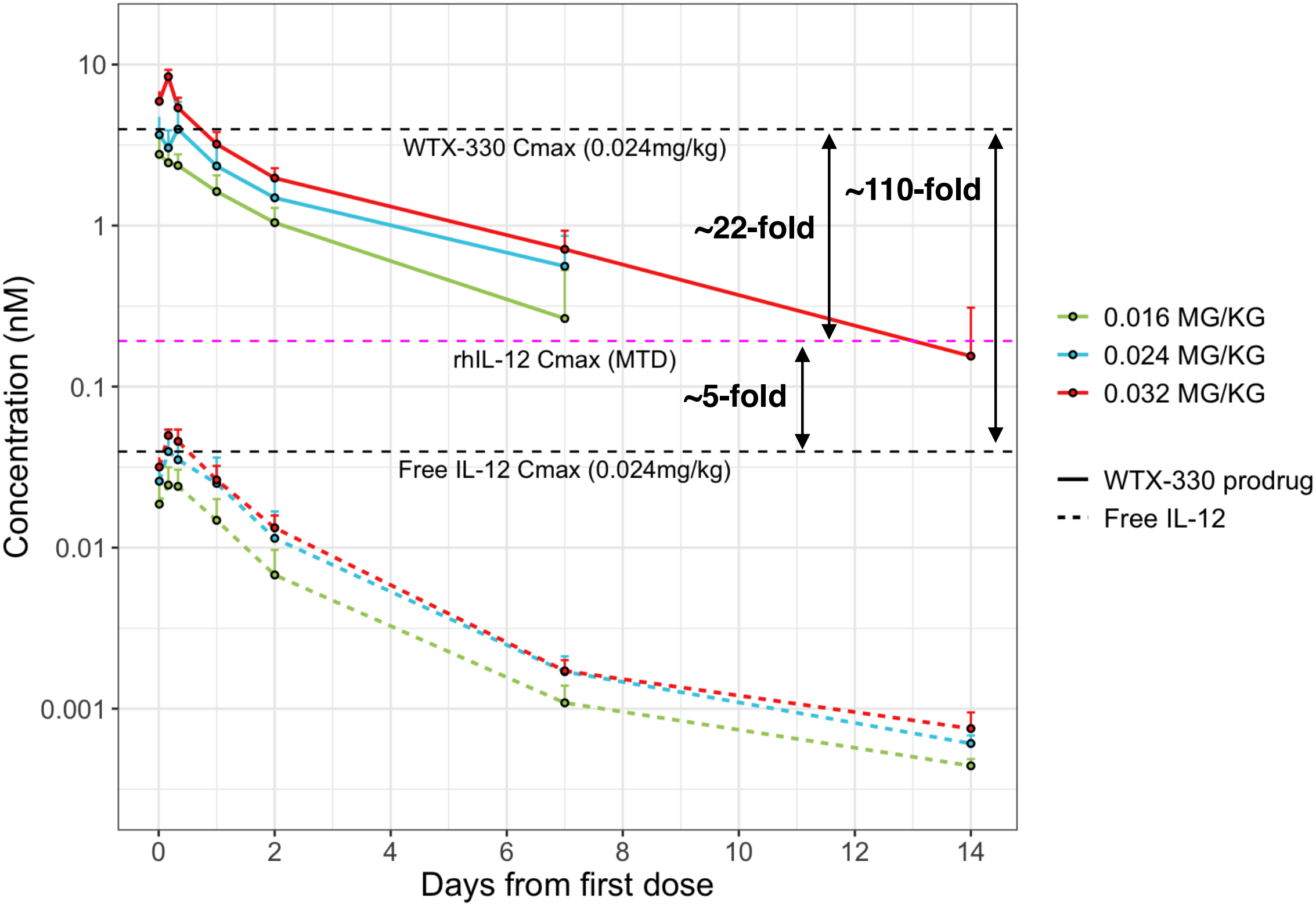
PK profile of WTX-330 and free (active) IL-12 after the first dose. Distinct assays were used to measure exposure of WTX-330 (prodrug) and free (active) IL-12 in plasma. Data points represent the mean ± SEM. Solid lines indicate exposure of prodrug whereas dotted lines indicate exposure of IL-12. Exposure data are shown for the first 14 days of treatment. Double arrows indicate that WTX-330 dosed at 0.024 mg/kg had a ∼22-fold higher C_max_ than rhIL-12 dosed at its maximum tolerated dose of 0.0005 mg/kg historically, but with a ∼5-fold lower C_max_ of free (active) cytokine. At 0.024 mg/kg WTX-330, free (active) IL-12 exposures were ∼110-fold lower than prodrug.

Plasma exposure of free IL-12 was substantially less than that of WTX-330 (**Figure 2, Supplementary Table 4**). Based on the C_max_ ratio, exposure of free IL-12 was less than 1% of prodrug exposure at each dose level. At 0.024 mg/kg WTX-330, the C_max_ of free IL-12 was nearly 110-fold lower than the C_max_ of the prodrug and ∼5-fold lower than the C_max_ of the rhIL-12 MTD (**Figure 2**). In summary, PK data showed that WTX-330 had markedly greater plasma exposure than rhIL-12 but with decreased exposure of free (active) IL-12.

### Immunogenicity

Antidrug antibodies (ADA) were measured in plasma samples obtained at baseline and on treatment (n=18). In total, ADA were detected in four (22%) patients but only two had treatment-induced ADA, defined as a negative baseline sample with one or more positive on-treatment samples. These results suggest that WTX-330 has a low immunogenicity risk.

### Intratumoral pharmacodynamics

To characterize the activity of WTX-330 in the tumor microenvironment, core needle biopsies were obtained at baseline and 3-4 weeks after initiation of therapy (i.e., 1–2 weeks after the second dose). Though no viable tumor was detected in on-treatment biopsies from the responding patient or the patient with tumor regression, paired tumor biopsies were obtained from multiple patients with stable disease or disease progression. Using the nCounter® Analysis System, tumor samples were analyzed for changes in expression of genes known to be regulated by IL-12/STAT4 signaling. These included genes encoding transcription factors (*TBX21, IRF1*), cytokines (*IFNG*, *IL21, TNFSF10*), cytokine receptor subunits (*IL12RB2*, *IL2RA*, *IL18R1*) and cytolytic proteins (*GZMB*, *PRF1*). In five of nine (56%) patients – all treated with the expansion dose of 0.024 mg/kg – on-treatment tumor biopsies showed increased expression of at least four IL-12/STAT4-regulated genes (**Figure 3a**). Although *IFNG* upregulation was not detected in two of these patients (i.e., 106-104, 110-105), both showed increased tumor expression of interferon-γ-regulated genes including *IDO1, CXCL9*, *CXCL10*, *CD274* and/or *HLA-E* (**Supplemental Figure 3**). All five patients also showed increased expression of subsets of genes encoding other chemokines (e.g., *CCL19*, *CCL21, FLT3LG*), proteins involved in antigen presentation (e.g., *HLA* genes, *PSMB8/9, TAP1/2*) and/or NK cell markers (*NCAM1*, *KLRC1, CD96*; **Supplemental Figure 3**). NCounter® analysis of paired tumor biopsies therefore demonstrated that WTX-330 treatment increased expression of IL-12/STAT4- and interferon-γ-regulated genes in the tumor microenvironment.

**Figure 3:**
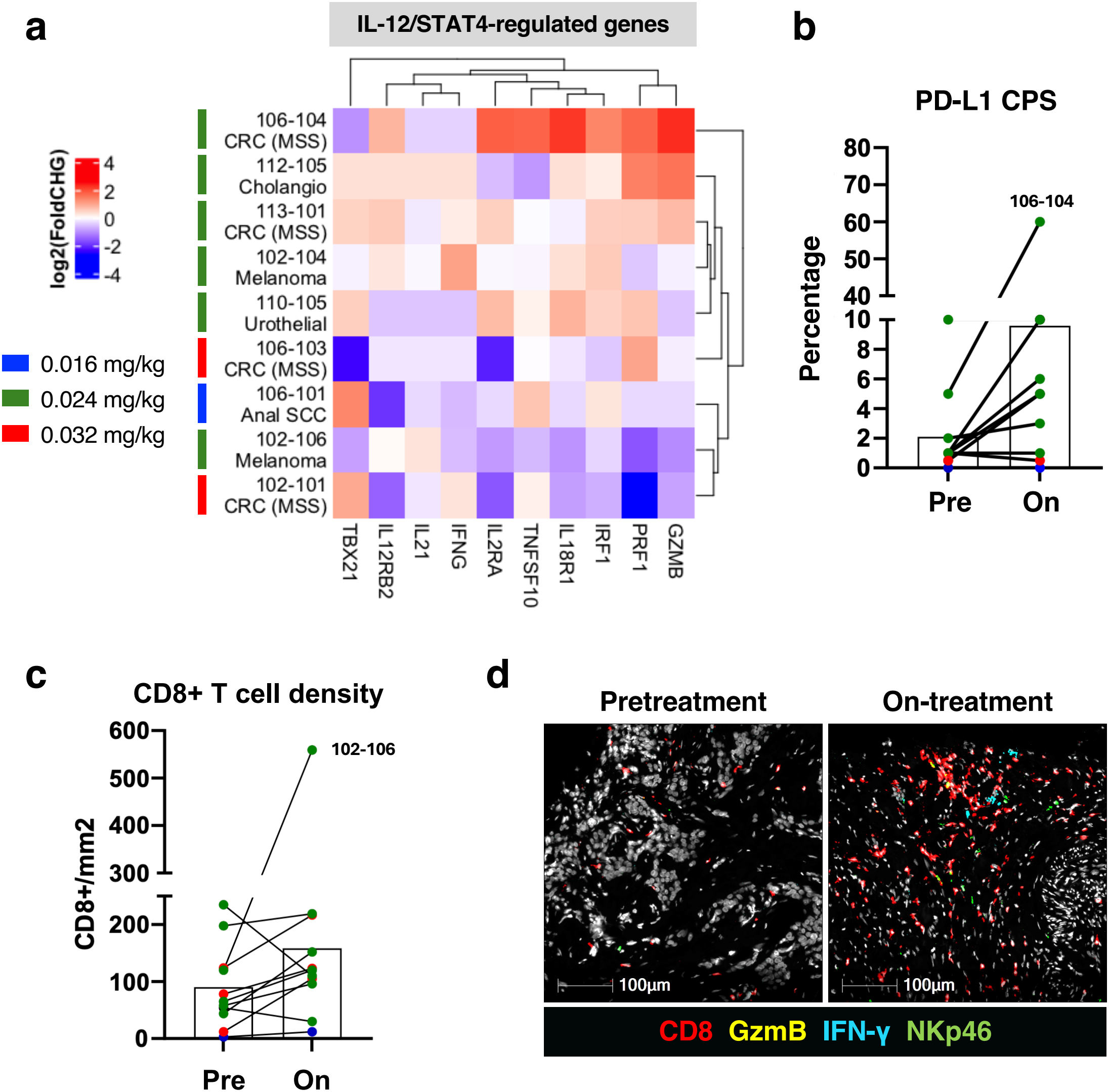
Pharmacodynamic effects of WTX-330 in the tumor microenvironment. a. Clustergram heatmap showing changes in expression of IL-12/STAT4-regulated genes by nCounter® analysis of paired tumor biopsies from individual patients. Tumor biopsies were obtained from the same anatomic site of disease at baseline and then 3-4 weeks after initiation of therapy. Note that for two patients with MSS CRC (106-104, 113-101) the biopsy analyzed was a liver metastatic lesion. b. Changes in the PD-L1 combined positive score (CPS) in paired tumor biopsies by quantitative immunohistochemistry. “Pre” indicates baseline sample and “On” indicates on-treatment sample. Bar graph overlays represent the mean values. c. Changes in the density of tumor infiltrating CD8+ T cells by quantitative immunofluorescence microscopy. Bar graph overlays represent the mean values. d. Representative images after staining tumor sections from a patient with MSS CRC (102-101) with antibodies against CD8, GzmB (granzyme B), IFN-γ (interferon-γ) and NKp46 (natural cytotoxicity triggering receptor 1). Abbreviations: MSS-microsatellite stable; CRC-colorectal cancer; Cholangio-cholangiocarcinoma; SCC-squamous cell cancer.

Notably, of the five patients whose tumors showed evidence of IL-12 pharmacodynamic activity, three patients (106-104, 113-101, 112-105) had tumor types typically considered refractory to immunotherapy, such as *KRAS*-mutated microsatellite stable (MSS) colorectal cancer and *BRAF* V600E-mutated cholangiocarcinoma^32–34^. Moreover, tumor biopsies from the patients with MSS CRC (106-104, 113-101) were obtained from liver metastases, which are characterized by a strongly immunosuppressive tumor microenvironment^35,36^. The remaining two patients had immunotherapy-sensitive tumor indications (i.e., melanoma, urothelial cancer) but had progressed on multiple lines of approved and investigational agents, including immunotherapy. Collectively, these findings demonstrated that WTX-330 treatment induced proinflammatory transcriptional changes in tumors that are either poorly responsive to or have developed resistance to standard immunotherapy.

The evidence of IL-12-mediated tumor immune activation in patients whose best responses to therapy were stable or progressive disease suggested that WTX-330 treatment also elicited counterregulatory mechanisms in the tumor microenvironment. In response to increased interferon-γ signaling, tumor and immune cells can upregulate the transmembrane protein PD-L1, which binds to PD-1 receptors on effector T cells to cause their functional inhibition^37^. By immunohistochemistry, the PD-L1 combined positive score (CPS) increased in 7 of 11 (64%) patients, with a mean 5.2-fold increase observed in on-treatment tumor biopsies compared to baseline (n=11; **Figure 3b**). Notably, a mean 6.9-fold increase was detected on treatment in the five patients whose tumors showed evidence of increased *IFNG* or interferon-γ-regulated gene expression by nCounter® analysis. The largest increase in the PD-L1 CPS (12-fold; 106-104) was detected in a MSS CRC liver metastatic lesion that also demonstrated the greatest upregulation of interferon γ-regulated genes (**Supplemental Figure 3a**). In summary, WTX-330 treatment caused increased expression of PD-L1 in the tumor microenvironment, likely as a counterregulatory response to increased interferon-γ.

Lastly, changes in tumor CD8+ T cell density were quantified by multiplexed immunofluorescence microscopy (mIF). Consistent with increased expression of T-cell-recruiting chemokine genes, WTX-330 treatment caused a mean 2.7-fold increase in intratumoral CD8+ T-cell density (n=11; **Figure 3c**). Increased tumor CD8+ T cell density was detected in 9 of 11 (82%) patients, including marked increases of 8.8-fold in a prostate neuroendocrine tumor, 4.7-fold in a melanoma and 4-fold in an anal squamous cell carcinoma. Patient 106-104, whose tumor exhibited the most robust induction of the T-cell chemoattractant genes *CXCL9*, *CXCL10*, *CCL19*, *CCL21*, and *XCL2* by nCounter® analysis, had a 3.5-fold increase in intratumoral CD8+ T-cell density. Tumors from patients receiving WTX-330 treatment also variably showed increased percentages of granzyme B+ CD8+ T cells, increased NK cell density and/or enhanced interferon-γ staining by mIF (**Figure 3d**). Overall, the data indicate that WTX-330 treatment caused increased CD8+ T cell infiltration in tumors, possibly reflecting increased expression of chemokine genes.

### Systemic immune activation

Although WTX-330 is a prodrug that was engineered to enhance IL-12 exposure in tumors, physiologically relevant exposures of free (active) IL-12 were detected by PK analysis (**Figure 2**) and 64% of patients developed a low or moderate grade CRS (**Figure 1**). To further characterize the CRS, a panel of cytokines was measured in plasma 24 and 48 hours after the first (Cycle 1 Day 1) and third (Cycle 2 Day 1) doses of WTX-330. The first dose of WTX-330 elicited a dose-dependent increase in plasma interferon-γ (**Supplementary Figure 4)**. Levels of IP-10 (CXCL10) and TNF-⍺ were also found to be elevated, and each had a positive linear correlation with interferon-γ (*r* = 0.75 and 0.68, respectively; **Supplementary Figure 5**). In contrast, IL-1⍺, IL-1β, IL-2, IL-4, IL-5, IL-13, IL-17A and GM-CSF were below the lower limit of quantification (< LLOQ), whereas IL-15 levels were detectable but unchanged. IL-6 levels were elevated in two patients who received tocilizumab for CRS^38^.

Following the third dose of WTX-330 (i.e., the 29^th^ day after treatment initiation), elevations of interferon-γ, IP-10 and TNF-⍺ in plasma were markedly diminished despite no evident change in exposure of WTX-330 or free (active) IL-12 with repeat dosing. The blunted effects of WTX-330 treatment on plasma cytokines were paralleled by an improvement in CRS severity and drug tolerability overall. Systemic IL-12 desensitization was previously described in association with rhIL-12 therapy and may in part be secondary to the counterregulatory cytokine IL-10^16,39^. In patients receiving WTX-330 treatment, plasma IL-10 levels were increased after the first dose and remained elevated after the third dose (**Supplementary Figure 4**). In summary, plasma cytokine profiling revealed that CRS occurring after WTX-330 treatment was associated with increased interferon-γ, IP-10 and TNF-⍺, primarily after the first dose.

### Antitumor activity

Eighteen patients were evaluable for efficacy. A woman in her 70s with *BRAF* wild-type, in-transit metastatic cutaneous melanoma (102-103) had a confirmed partial response (PR) per RECIST 1.1 following treatment with 0.024 mg/kg WTX-330 (**Figure 4a**). Five additional patients had SD on at least one restaging scan, including a woman in her 70s with mucosal melanoma (102-105) who had a 23% target lesion reduction at 8 weeks following treatment with 0.024 mg/kg (**Figure 4b**). Two patients with MSS CRC, a patient with pancreatic ductal adenocarcinoma and a patient with non-small cell lung cancer also each had a best overall response of SD. Of these patients, a man in his 50s with MSS CRC (102-101) who had progressed on seven prior lines of therapy had SD for 24 weeks. In addition, an woman in her 80s with pancreatic ductal adenocarcinoma (103-103) who had progressed on combination chemotherapy and chemotherapy/radiation had a 0% change in target lesions at 8 weeks and remained on therapy for 16 weeks. Both patients had disease progression documented prior to enrolling in the study.

**Figure 4:**
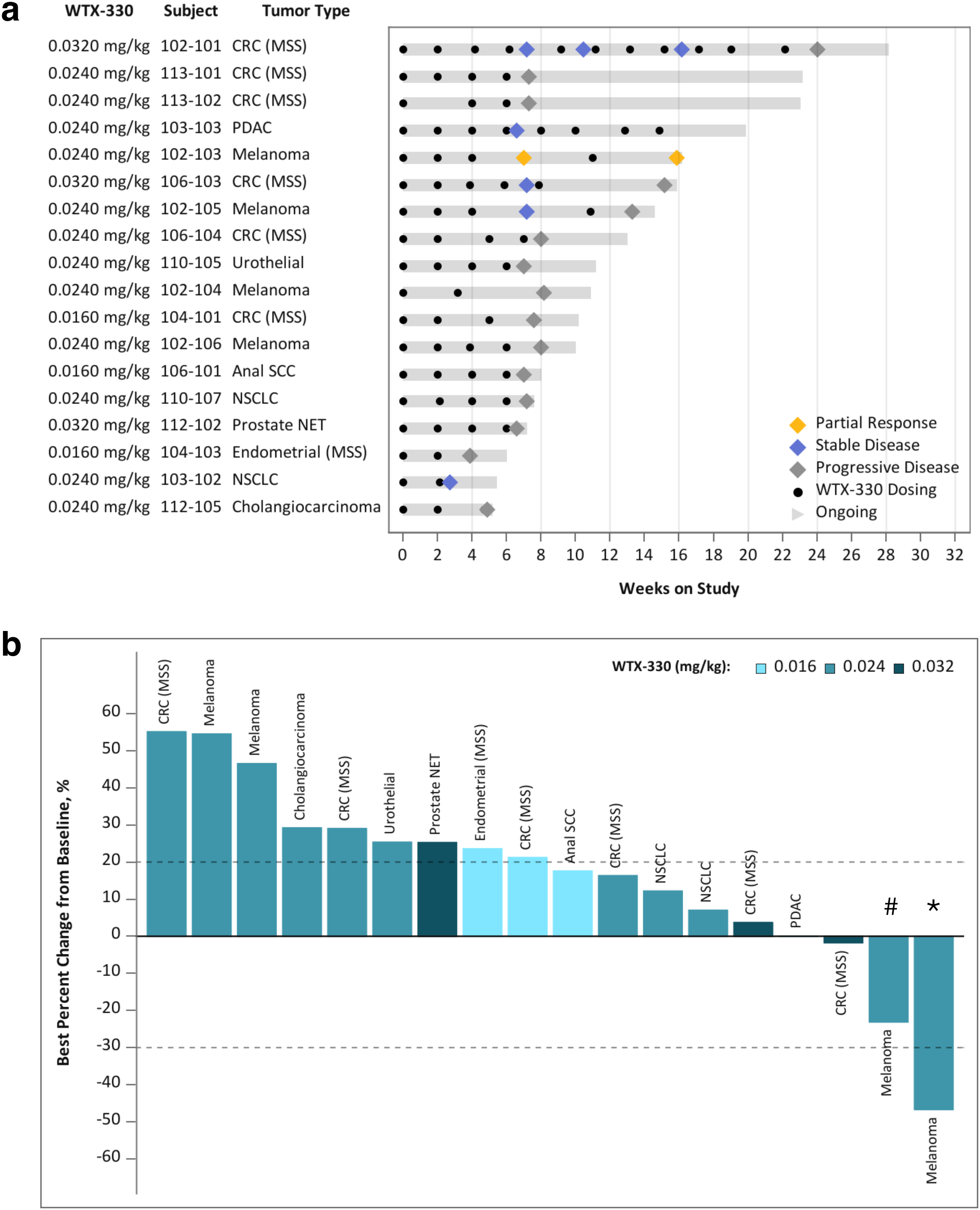
Evidence of WTX-330 monotherapy antitumor activity. a. Swimmer plot showing objective responses and WTX-330 dosing by weeks on study for all efficacy evaluable patients (n=18). b. Waterfall plot showing the best percent change in the target lesion sum of diameters from baseline for each evaluable patient. Abbreviations: MSS–microsatellite stable; CRC–colorectal cancer; NET–neuroendocrine tumor; SCC–squamous cell cancer; NSCLC–non-small cell lung cancer. (_*_) indicates a patient with cutaneous melanoma with a confirmed PR; (#) indicates a patient with a mucosal melanoma who had SD with a 23% target lesion reduction at 8 weeks.

The melanoma patient with an objective response (102-103) had progressed while receiving adjuvant pembrolizumab and presented with an enlarged right inguinal lymph node, diffuse right lower extremity (RLE) cutaneous metastases and a melanomatous ulcer (**Figures 5a, b**). After two doses of 0.024 mg/kg WTX-330, and approximately 4 weeks after initiating therapy, an excisional biopsy of the RLE lesion showed no tumor. After three doses, many melanoma nodules in the RLE had flattened and/or regressed (**Figure 5c**). Restaging studies at 8 weeks demonstrated a 47% reduction in a cluster of skin nodules that served as the target lesion for RECIST, consistent with a PR. Punch biopsies of two pigmented lesions, one flat and one raised, were each negative for SOX-10 staining (tumor) but contained melanophages, extracellular melanin deposits and debris (**Figure 5d**). PET-CT imaging of the RLE revealed markedly decreased tumor metabolic activity compared to a pretreatment scan (**Figure 5e**). A fourth dose of WTX-330 was administered and the PR was confirmed at 16 weeks with sustained regression of the target lesion and normalization of a non-target right inguinal lymph node. The patient discontinued treatment due to a treatment-related Grade 3 anemia but had stable regression of RLE cutaneous nodules and resolution of the melanomatous ulcer ∼12 weeks after the final dose with no additional anticancer therapy (**Figures 5f, g**). In summary, this patient with an objective response, a second with tumor regression and several other patients with stable disease provided evidence of WTX-330’s monotherapy antitumor activity.

**Figure 5:**
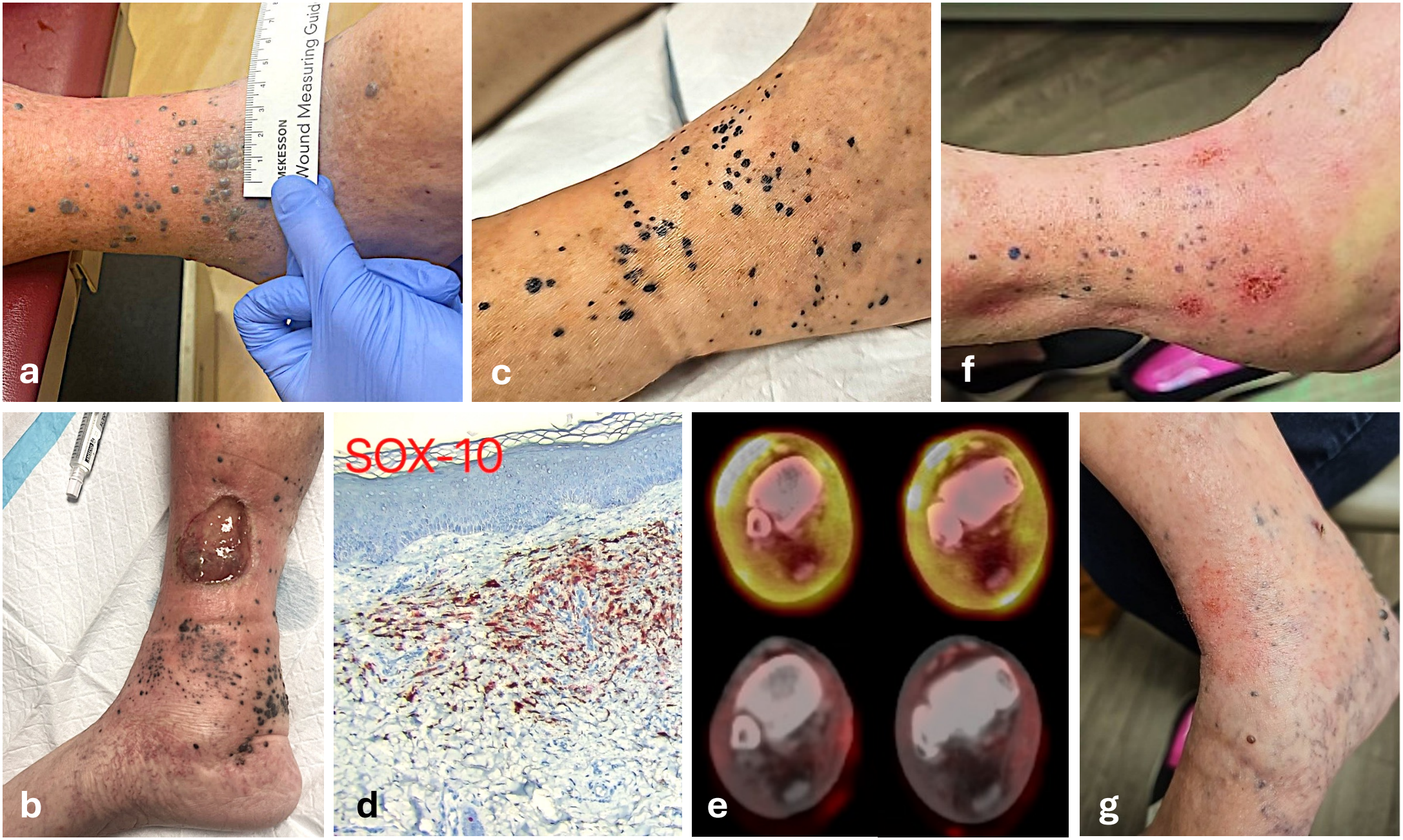
A woman in her 70s with anti-PD-1-refractory cutaneous melanoma who had a confirmed partial response to WTX-330 treatment. a. Melanoma nodules on the lateral aspect of the right lower extremity (RLE) prior to initiation of WTX-330 therapy. b. Melanomatous ulcer and nodules on the medial aspect of the RLE prior to initiation of WTX-330 therapy. c. Flattening and regression of melanoma nodules on the lateral RLE after three doses of WTX-330. d. Punch biopsies of pigmented lesions after three doses of WTX-330 were negative for SOX-10 staining but showed melanophages, extracellular melanin deposits and debris. e. Cross-sectional PET-CT images of the RLE demonstrating progression on adjuvant pembrolizumab (*top*) and a metabolic response to WTX-330 (*bottom*). f. Durable regression of melanoma nodules observed on the lateral RLE approximately 12 weeks after cessation of WTX-330 treatment. g. Healed melanomatous ulcer with durable regression of melanoma nodules on the medial RLE approximately 12 weeks after cessation of WTX-330 treatment.

## Discussion

Interleukin-12 has long been regarded as an attractive candidate for cancer immunotherapy because of its ability to promote Th1 immunity, activate cytotoxic lymphocytes and cause tumor regression in patients with advanced solid tumors and lymphomas^2,5^. However, clinical development of rhIL-12 was constrained by severe toxicities (including deaths) and no IL-12 therapy has achieved regulatory approval to date. In this first-in-human study, the tumor-activated IL-12 prodrug WTX-330 demonstrated evidence of antitumor activity together with a generally manageable safety profile in heavily pretreated patients with advanced solid tumors. These findings provide the first clinical validation of a prodrug engineering strategy to improve the toxicity profile of IL-12 while simultaneously producing the desired immunological changes in tumor microenvironment. The cytokines IL-2 and IFN-⍺ have been similarly engineered for conditional activation in tumors, with preclinical data and preliminary clinical reports showing promising results^29,30,40,41^.

The favorable therapeutic index of WTX-330 in patients likely reflects several complementary engineering strategies intended to preserve IL-12 potency while limiting its systemic toxicity^27^. WTX-330 utilizes a wild type IL-12 molecule rather than a mutein, and the IL-12 released following WTX-330 activation demonstrates an identical EC_50_ and E_max_ as rhIL-12 *in vitro*^27^. To limit systemic immune activation, WTX-330 was engineered with an anti-IL-12 inactivation domain, or “mask,” that inhibits the cytokine from binding its receptors in the periphery while the prodrug remains intact. As evidence of the competency of the inactivation domain, WTX-330 administered at its RD of 0.024 mg/kg had a 22-fold higher C_max_ than rhIL-12 administered at its maximum tolerated dose of 0.0005 mg/kg historically^15^. WTX-330 also includes a half-life extension domain to enhance systemic and tumor exposure while extending the dosing interval. Activation of WTX-330 in tumors is achieved via proteolytic cleavage of two identical linker sequences, which releases IL-12 from the inactivation and half-life extension domains. The linkers in WTX-330 were identified through extensive screening of novel protease substrates in dissociated human tumors, counter-screening in normal human tissues, and subsequent validation in tumor-bearing and healthy animal models^27^.

The clinical and biomarker data reported here provide the first evidence that a tumor-activated IL-12 prodrug can enable systemic delivery of wild type IL-12 to produce the intended proinflammatory effects in solid tumors. Evidence of clinical antitumor activity included an objective response in one patient, tumor regression in a second and tumor stasis (∼0% tumor growth over 8 weeks) in two additional patients. Biomarker evidence of IL-12 activity in tumors included upregulation of IL-12- and interferon-γ regulated genes, increased PD-L1 expression and greater CD8+ T-cell infiltration. These immunological changes were detected even in tumor types and at disease sites typically considered resistant to immunotherapy, such as MSS CRC and liver metastases. Collectively, the clinical and biomarker data suggest that systemic administration of WTX-330 resulted in biologically relevant IL-12 exposures in the tumor microenvironment.

At its RD of 0.024 mg/kg, WTX-330 had a generally manageable toxicity profile permissive of outpatient administration. The most frequently occurring toxicities – CRS, chills and reversible liver function test abnormalities – were similar in character to rhIL-12 but less severe. This observation suggests that exposure of free IL-12, which at 0.024 mg/kg WTX-330 was ∼5-fold less than the historical MTD of rhIL-12, best accounts for the observed toxicities. Although CRS is a heterogenous condition characterized by elevation of distinct cytokines depending on the specific trigger^42^, plasma cytokine profiling revealed that WTX-330-associated CRS was driven primarily by interferon-γ and TNF-⍺. The IL-6 receptor antagonist tocilizumab was empirically administered to several patients to treat CRS but did not demonstrate clear clinical benefit, consistent with infrequent elevation of IL-6 in plasma. Notably, levels of interferon-γ and TNF-⍺ were markedly diminished after the third dose of WTX-330 compared to after the first dose, correlating with reduced occurrence and/or severity of CRS. As no apparent change in WTX-330 or free (active) IL-12 exposure was detected in plasma, the data suggest that peripheral IL-12 desensitization best accounts for the reduced elevations of interferon-γ and TNF-⍺. Multiple possible mechanisms have been described in the literature to account for peripheral IL-12 desensitization, including increased levels of the counterregulatory cytokine IL-10^39^. Though not fully explored here, levels of IL-10 were elevated in plasma after both the first and third dose of WTX-330.

Although WTX-330 demonstrated evidence of clinical antitumor and intratumoral IL-12 pharmacodynamic activity, the overall response rate in this study was modest (6% or 1 in 18 patients). Several factors may have contributed to this finding. First, the study enrolled patients who had progressed on multiple lines of standard and even investigational therapies, likely enriching for tumors that harbored one or more immunotherapy resistance mechanisms. If true, WTX-330 might be expected to have greater clinical activity in patients who are less heavily pretreated. Second, WTX-330 treatment was found to cause PD-L1 upregulation in the tumor microenvironment, a known adaptive resistance mechanism that inhibits the function of activated CD8+ effector T cells. The increased PD-L1 expression detected in patients receiving WTX-330 treatment, which was also observed in tumor-bearing mice treated with mWTX-330, was likely a consequence of interferon-γ exposure in the tumor microenvironment^31,37^. Consistently, tumors that demonstrated evidence of increased *IFNG* or interferon-γ-regulated gene expression had the largest increases in the PD-L1 CPS. These findings provide a compelling biological rationale for combining WTX-330 with PD-(L)1 blockade, and preliminary experiments conducted in syngeneic mouse tumor models have shown that the combination can enhance antitumor activity compared to either agent used alone. Third, it is unknown whether the IL-12 desensitization phenomenon detected in the periphery may also act in the tumor microenvironment to limit the magnitude and/or duration of IL-12 pharmacodynamic activity. Although direct evaluation of intratumoral desensitization would require serial biopsies of the same lesion and therefore be challenging to assess in clinical studies, this possibility warrants further investigation. If confirmed, combination strategies that aim to restore IL-12 activity or use IL-12 initially for immune priming may help to improve the depth and durability of WTX-330 antitumor immune responses^17,43^. Additional determinants of a low response rate – including tumor antigenicity, alternative immunosuppressive pathways and spatial heterogeneity of tumor immune activation – also warrant further investigation.

This first-in-human study of WTX-330 had several limitations. First, the small sample size and heterogeneous patient population preclude the generalization of clinical and tumor biomarker findings across specific indications, treatment histories, or patterns of resistance. Therefore, these findings warrant further evaluation of WTX-330 in larger, more homogenous patient cohorts. The clinical and tumor biomarker data suggest that relapsed/refractory cutaneous melanoma and MSS CRC – both of which represent substantial unmet medical needs – are logical indications for future studies. Second, proteolytic activation of WTX-330 in tumors was not directly demonstrated (e.g., by detection of cleavage products) due to technical limitations. Nonetheless, the clinical and biomarker data together provide strong evidence of WTX-330 activation and IL-12 exposure in tumors of treated patients. Third, the molecular mechanisms associated with response to WTX-330 could not be fully characterized because no viable tumor was obtained in on-treatment biopsies from the objective responder or the patient with tumor regression. Future studies could address this gap by collecting tumor biopsies from patients earlier in their treatment course (i.e., after the first dose rather than after the second dose).

In conclusion, the data presented show that WTX-330 can deliver systemic IL-12 therapy to patients with improved tolerability compared to rhIL-12, while also inducing the desired pharmacodynamic effects in tumors such as IL-12/interferon-γ pathway activation and CD8+ effector T cell infiltration. Beyond establishing clinical proof-of-mechanism for WTX-330, these findings clinically validate a tumor-activated prodrug strategy to more safely deliver potent proinflammatory cytokines to patients than was previously possible using traditional recombinant cytokines. The broader applicability of this approach is further supported by the clinical experience with WTX-124, a wild type IL-2 prodrug that utilizes identical linkers as WTX-330. Preliminary clinical data has shown that WTX-124 produces durable complete and partial responses as a monotherapy without causing vascular leak syndrome, a life-threatening toxicity of approved high dose recombinant IL-2 therapy^40^. Taken together, these findings support continued investigation of conditional activation as an innovative engineering strategy to harness the potent antitumor effects of cytokines while limiting their systemic toxicity.

## Methods

### WTX-330 drug product

WTX-330 is a 99.6 kD INDUKINE^TM^ molecule or prodrug engineered using wild-type sequences encoding the human IL-12 p35 and p40 chains. In WTX-330, a wild type IL-12 heterodimer is linked via short, proprietary protease substrates to both an anti-human serum albumin single domain antibody for half-life extension and to an anti-IL-12 single-chain variable fragment for inactivation^27^. WTX-330 was recombinantly expressed in CHO-K1 cells and then purified to generate the WTX-330 drug substance. The WTX-330 drug product was a sterile lyophilizate reconstituted at the clinical sites with sterile water to form a liquid solution for IV administration. Following reconstitution, the drug concentration was 5.0 mg/mL with an extractable volume of ≥ 2.0 mL. The reconstituted solution was pH 5.5 and included 50 mM sodium citrate, 240 mM sucrose and 0.02% w/v polysorbate 80 as excipients. Vials of WTX-330 drug product were stored at 2 to 8°C. Following reconstitution, the drug solution was stable for up to 8 hours at ambient temperature and for an additional 16 hours at 2 to 8°C.

### Phase 1 study design

WTX-330x2101 was a first-in-human, Phase 1, multicenter, open-label, dose escalation and dose expansion study of WTX-330 in adult patients with advanced or metastatic solid tumors or non-Hodgkin lymphoma (NCT05678998). The study was conducted at seven clinical sites in the United States in accordance with the principles of the Declaration of Helsinki and Good Clinical Practice guidelines. IRB approval was obtained at each clinical site and all patients provided written informed consent prior to enrollment.

Part 1 of the study was a dose escalation and Part 2 was a dose expansion conducted in two arms, A and B (see patient eligibility criteria below). WTX-330 was administered as a 15-minute intravenous infusion via syringe pump on Days 1 and 15 (i.e., every 2 weeks, Q2W) of each 28-day treatment cycle. The dose administered to each patient was based on body weight. A starting dose level of 0.016 mg/kg was selected based on an integrative analysis of safety and PK data from non-Good Laboratory Practice (GLP) and GLP toxicological studies in cynomolgus monkeys, pharmacology studies in tumor-bearing mice and published clinical reports of rhIL-12 therapy in human subjects. A total of eight provisional dose levels were defined for Part 1 as well as a -1 dose if the starting dose was not tolerated. Cohorts of three to six patients were enrolled at each dose level. To help ensure patient safety, patients were monitored for 24 hours after the first dose. In addition, dosing of the first two patients in each cohort was staggered by at least seven days.

Dose escalation was guided by an adaptive Bayesian logistic regression model (BLRM) with overdose control (EWOC)^44^. At least three patients were required to have completed the 28-day dose-limiting toxicity (DLT) assessment period and their data reviewed by a dose escalation committee comprised of study investigators and the Sponsor’s medical monitor prior to enrollment of patients in a new dose cohort. No intrapatient dose escalation was allowed. The recommended dose (RD) for expansion was determined based on an integrative analysis of all clinical safety, tolerability, efficacy, pharmacokinetic (PK) and pharmacodynamic (PD) data but also considered nonclinical pharmacology and toxicology data.

### Study objectives

The primary objectives of the dose escalation (Part 1) were to evaluate the safety and tolerability of WTX-330 and to determine its maximum tolerated dose (MTD) and/or RD. The primary objectives of the dose expansion (Part 2) were to further characterize safety and tolerability and to evaluate antitumor activity. Secondary objectives included characterization of the WTX-330 PK profile (both intact prodrug and free IL-12), evaluation of WTX-330 immunogenicity, assessment of changes in immune biomarkers in blood and in baseline and on-treatment tumor biopsies, evaluation of the duration of response and determination of progression-free and overall survival.

### Eligibility criteria

All patients were required to be ≥18 years of age with a confirmed diagnosis of a relapsed and/or refractory locally advanced or metastatic tumor for which standard therapy was ineffective, did not exist or was not tolerated. In Part 2 – Arm A, patients were required to have an indication for which an immune checkpoint inhibitor was indicated/approved (e.g., cutaneous melanoma, renal cell carcinoma, non-small cell lung cancer) and have demonstrated either primary or secondary resistance to such therapy. Primary resistance was defined as disease progression or stable disease <6 months as the best response after at least 6 weeks of exposure to anti-PD-(L)1 therapy. Secondary resistance was defined as disease progression ≥6 months after initiation of anti-PD-(L)1 therapy in patients who demonstrated objective clinical benefit (i.e., CR, PR or SD >6 months per RECIST 1.1). Patients who discontinued anti-PD-(L)1 therapy for toxicity or for other reasons besides disease progression were ineligible, as were patients with Hodgkin lymphoma. In Part 2 – Arm B, patients were required to have a tumor type for which anti-PD-(L)1 therapy was neither indicated nor approved (e.g., pancreatic ductal adenocarcinoma, microsatellite-stable [MSS] colorectal carcinoma, castrate-resistant prostate cancer (CRPC), non-Hodgkin lymphoma) and to be naïve to such therapy. Patients with primary CNS malignancies were ineligible for the study.

In addition, all patients were required to have an Eastern Cooperative Oncology Group (ECOG) performance status of 0 or 1, at least one measurable lesion per RECIST 1.1^45^ and adequate organ and bone marrow function per prespecified criteria. HIV-infected patients were required to be receiving antiretroviral therapy and demonstrate adequate control of their infection. All patients had to agree to undergo a pre- and on-treatment biopsy of a primary or metastatic solid tumor or lymphoma lesion. Patients of reproductive potential had to agree to highly effective birth control for the duration of treatment and for four months after the last dose.

### Assessments

The safety profile of WTX-330 was assessed by monitoring for adverse events, which were graded according to the National Cancer Institute Common Terminology Criteria for Adverse Events (NCI CTCAE) version 5.0 [U.S. National Cancer Institute (NCI), Cancer Therapy Evaluation Program (CTEP) 2017]. Cytokine release syndrome (CRS) was graded according to the American Society for Transplantation and Cellular Therapy (ASTCT) criteria^46^. DLTs were explicitly defined in the protocol and the frequency of their occurrence in the first cycle (i.e., first 28 days) of therapy was modeled by the BLRM to help guide dose escalation decisions. Cross-sectional imaging studies were performed at baseline and then every 8 weeks thereafter to evaluate tumor burden. Responses to therapy were assessed locally using Response Evaluation Criteria in Solid Tumors (RECIST) version 1.1^45^ and were confirmed by repeat imaging 4-6 weeks after initial detection.

### Pharmacokinetic assays and analysis

Blood samples were collected at prespecified timepoints to measure plasma concentrations of Total IL-12 (∼WTX-330) and free (active) IL-12. Though total IL-12 included concentrations of WTX-330 and free IL-12, this value closely approximated WTX-330 exposure as free IL-12 levels were orders of magnitude lower than WTX-330. Total IL-12 was measured using an electrochemiluminescence immunoassay. A capture antibody (anti-human IL-12/IL-23 p40 monoclonal antibody) was immobilized on a 96-well plate, bound analyte was detected with a biotinylated polyclonal anti-human IL-12 antibody and signal was generated via streptavidin-SULFO-TAG, with response directly proportional to analyte concentration. Back-calculated concentrations were derived using a 5-parameter logistic (5PL) fit with 1/Y² weighting. Free IL-12 was measured using the V-PLEX Human IL-12p70 multiplex immunoassay (Meso Scale Discovery), based on the same electrochemiluminescence detection principle, with back-calculated concentrations derived using a 4-parameter logistic (4PL) fit with 1/Y² weighting. PK parameters were derived by standard non-compartmental analysis using Phoenix WinNonlin version 8.3.4 (Certara, NJ, USA).

### Pharmacodynamic assays and analysis

Peripheral blood was collected at baseline and again at 24 and 48 hours after the first and third dose of WTX-330 to measure plasma cytokine levels using two 10-plex electrochemiluminescence panels and a single plex assay for the following analytes: IL-1α, IL-1β, IL-2, IL-4, IL-5, IL-6, IL-7, IL-8, IL-10, IL-12p40, IL-12 p70, IL-13, IL-15, IL-16, IL-17A, interferon-γ, IP-10, GM-CSF, TNF-α, TNF-β and VEGF (V-plex Plus, Mesoscale Discovery). All assays were performed as per the manufacturer’s instructions. Cytokine concentrations were interpolated from non-linear regression of the standard curve for each respective analyte.

To assess intratumoral WTX-330 (IL-12) pharmacodynamic activity, fresh core needle tumor biopsies were obtained at baseline and then 7-14 days after the second dose of WTX-330 (i.e., 3-4 weeks after initiation of therapy). Tumor samples were formalin fixed, paraffin embedded and stained with H&E. Changes in tumor gene expression were detected with the nCounter® Pan Cancer Immune Profiling Panel (Bruker Spatial Biology) using RNA extracted from FFPE slides. Prior to data analysis, raw data were background corrected and normalized using spiked-in positive controls and housekeeping gene expression. IL-12- and interferon-γ-regulated genes were identified in the published literature. PD-L1 expression was analyzed by immunohistochemistry (Clone 22C3, Dako companion diagnostic). CD8+ T and NK cell infiltration and activation were assessed by quantitative multiplexed immunofluorescence microscopy for the following markers (reagents): CD8 (Clone C8/114B), NKp46 (Clone EPR22403), Granzyme B (Clone GrB-7) and interferon-γ (Clone EPR22403-57). Primary antibodies were detected using Opal Fluorescence reagents (Akoya Biosciences) and whole slides scans were generated using a Vectra Polaris imager (Akoya Biosciences). Image analysis was performed using Halo software with the Highplex algorithm from Indica Labs with modification.

### Statistics

The database lock date was March 5, 2025. All analyses were descriptive. The safety evaluable population included all patients who received at least one dose of WTX-330 and had at least one post-baseline safety assessment. The efficacy evaluable population included all patients who received at least one dose of WTX-330 and underwent both baseline and post-baseline disease assessment, or who did not undergo a post-baseline disease assessment due to death. AEs were summarized by frequency, severity, and relationship to the study drug. The objective response rate was calculated as the proportion of patients with a confirmed complete or partial response per RECIST 1.1.

## Data Availability

All clinical data produced in this study are available online at ClinicalTrials.gov
See: https://clinicaltrials.gov/study/NCT05678998?tab=results

## Acknowledgements

The Sponsor is grateful to study sites, investigators and most of all the patients and their families for their participation in this clinical trial. The authors are also grateful to Michael Atkins, MD, for his thoughtful review of the manuscript and his critical feedback.

## Author Contributions

D.M., M.O., J.L., C.F., I.I.R., M.A.B and J.C.M. were clinical investigators for the study, enrolling and treating patients at their institutions; participating in dose escalation committee, safety and investigator meetings; and contributing to manuscript preparation and review. D.M. enrolled the highest number of patients and J.C.M. enrolled the second highest number. All investigators reviewed and/or edited the manuscript and approved of its submission.

S.S.C. wrote the study protocol, acted as the Sponsor’s medical monitor for the study, oversaw study conduct, led meetings with Investigators and their study teams, prepared the data tables, contributed to figure preparation and wrote the manuscript while coordinating the contributions of other authors.

R.I. supervised the writing of the protocol and provided oversight of all aspects of study conduct as the Sponsor’s Chief Medical Officer.

K.K.S. oversaw the collection, analysis and interpretation of PK and ADA data, contributed to analysis and interpretation of the biomarker data and prepared figures for the manuscript.

K.M. oversaw the collection, analysis and interpretation of the biomarker data and prepared biomarker figures for the manuscript.

S.P. oversaw all operational aspects of study conduct at the clinical sites, including enrollment of patients.

M.C.R. contributed to the study design and statistical aspects of the study protocol, modeled adverse event data during the dose escalation, analyzed the clinical data and prepared several figures.

