## Supplemental Figure 1 for "First-in-human clinical trial of WTX-330, a tumor-activated IL-12 molecule, in patients with advanced solid tumors"

### Dose Escalation (Part 1)

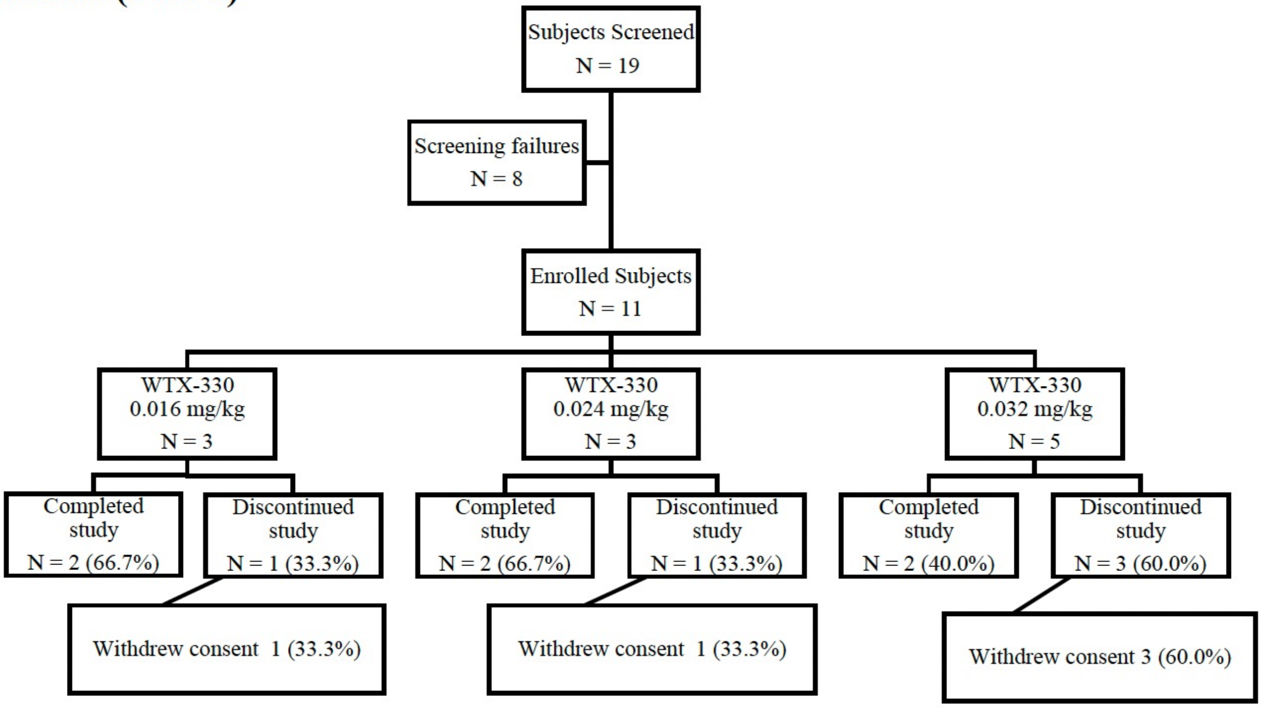



### Discontinuation of Study Treatment (N) and Reasons:

| (N = 3) | |
| --- | --- |
| Progressive disease: | |
| Radiological | 3 (100%) |

| (N = 3) | |
| --- | --- |
| Adverse event | 1 (33.3%) |
| Progressive disease: | |
| Radiological | 1 (33.3%) |
| Withdrew consent | 1 (33.3%) |

| (N = 5) | |
| --- | --- |
| Adverse event | 1 (20.0%) |
| Progressive disease: | |
| Radiological | 2 (40.0%) |
| Clinical | 1 (20.0%) |
| Withdrew consent | 1 (20.0%) |

**Legend**: CONSORT-style flow diagram for patients participating in the dose escalation part of the study (Part 1). The specific reasons for discontinuation of WTX-330 treatment are summarized below.
