## Supplemental Figure 2 for "First-in-human clinical trial of WTX-330, a tumor-activated IL-12 molecule, in patients with advanced solid tumors"

### Dose Expansion (Part 2)

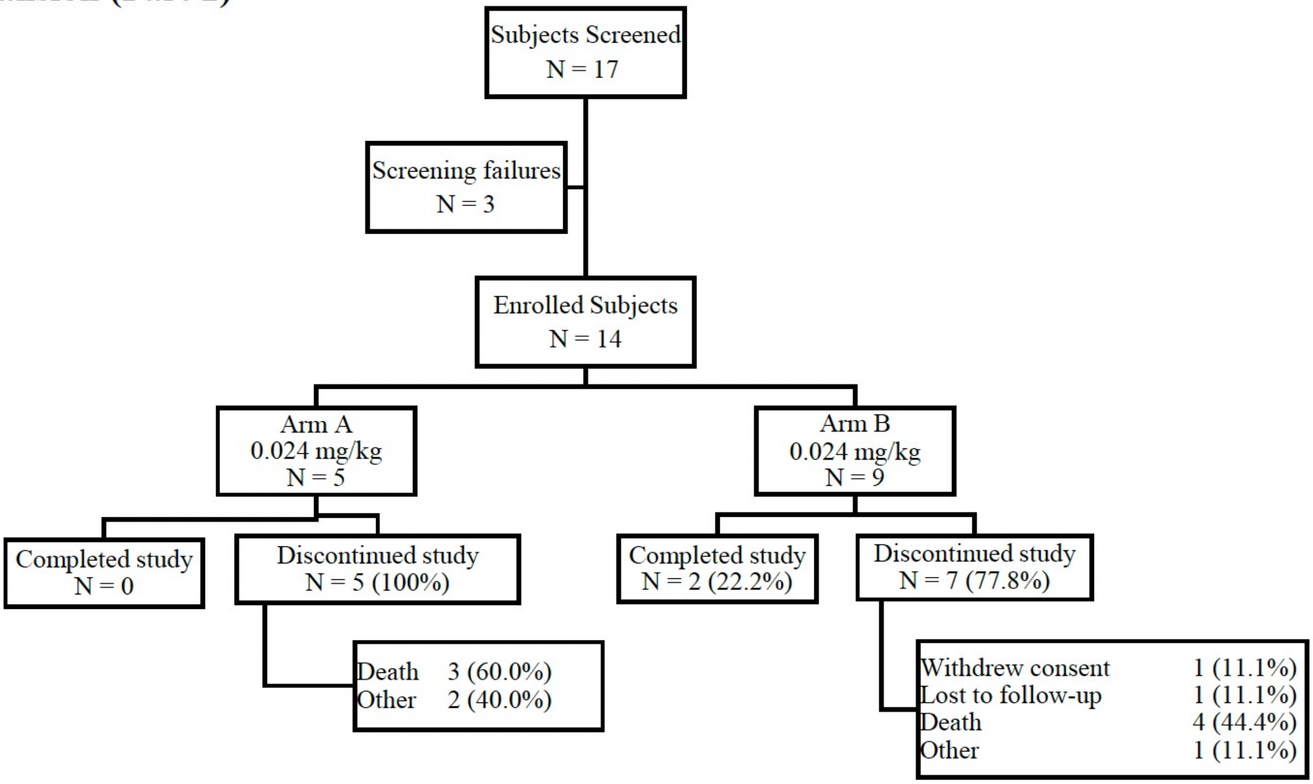



### Discontinuation of Study Treatment (N) and Reasons:

| (N = 5) | |
| --- | --- |
| Progressive disease: | |
| Radiological | 4 (80.0%) |
| Clinical | 1 (20.0%) |

| (N = 9) | |
| --- | --- |
| Adverse event | 2 (22.2%) |
| Progressive disease | |
| Radiological | 3 (33.3%) |
| Clinical | 2 (22.2%) |
| Withdrew consent | 1 (11.1%) |
| Other | 1 (11.1%) |

**Legend**: CONSORT-style flow diagram for patients participating in the dose expansion part of the study (Part 2). The specific reasons for discontinuation of WTX-330 treatment are summarized below.
