## Supplemental Figure 3 for "First-in-human clinical trial of WTX-330, a tumor-activated IL-12 molecule, in patients with advanced solid tumors"

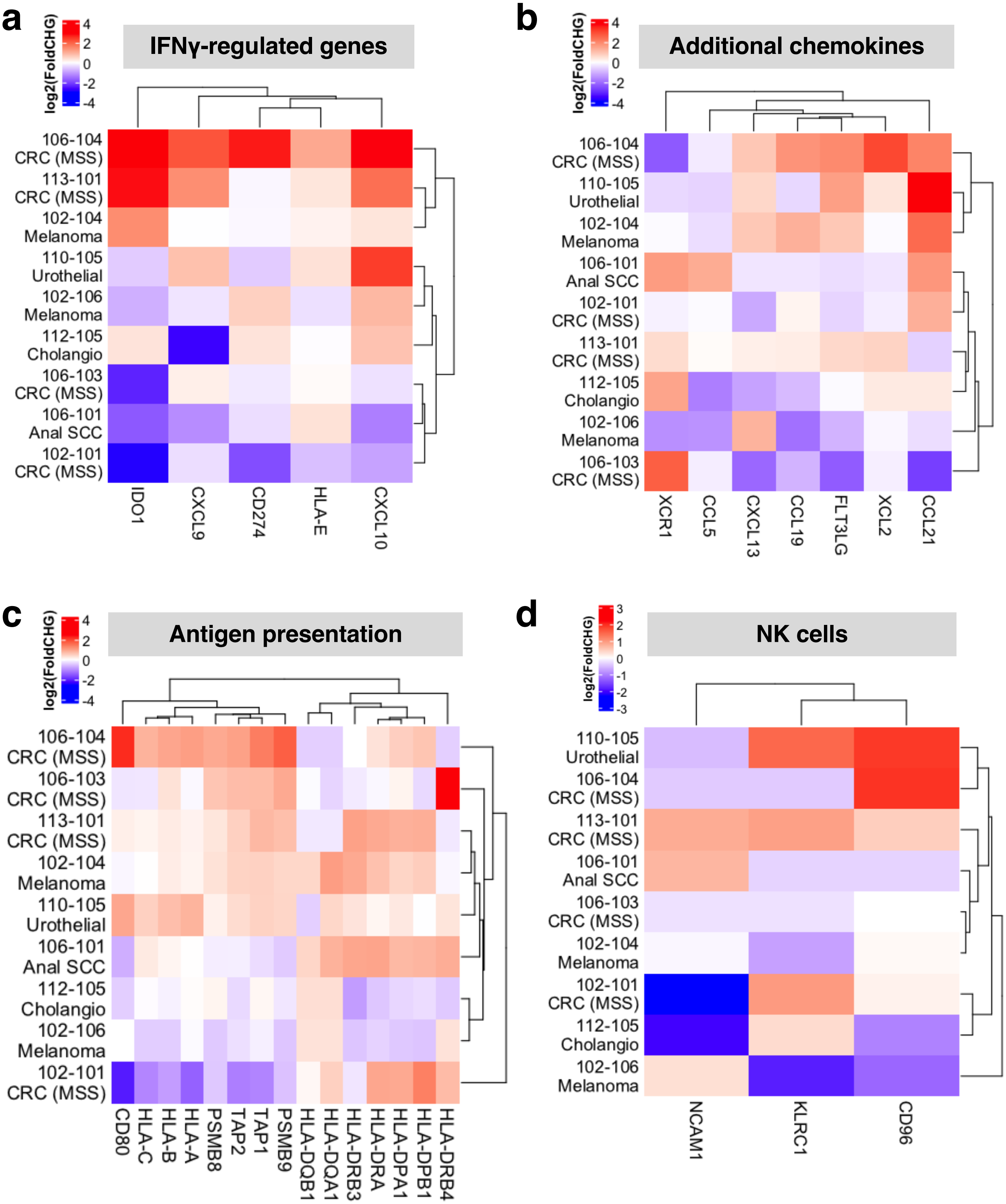



**Legend**: Clustergram heatmaps for changes in expression of (a) IFNγ-regulated genes; (b) genes encoding various chemokines; (c) genes encoding proteins involved in antigen presentation; and (d) genes expressed in NK cells. Data were generated by nCounter® analysis of paired tumor biopsies obtained from patients at baseline and at 3-4 weeks on therapy.
