## Supplemental Figure 4 for "First-in-human clinical trial of WTX-330, a tumor-activated IL-12 molecule, in patients with advanced solid tumors"

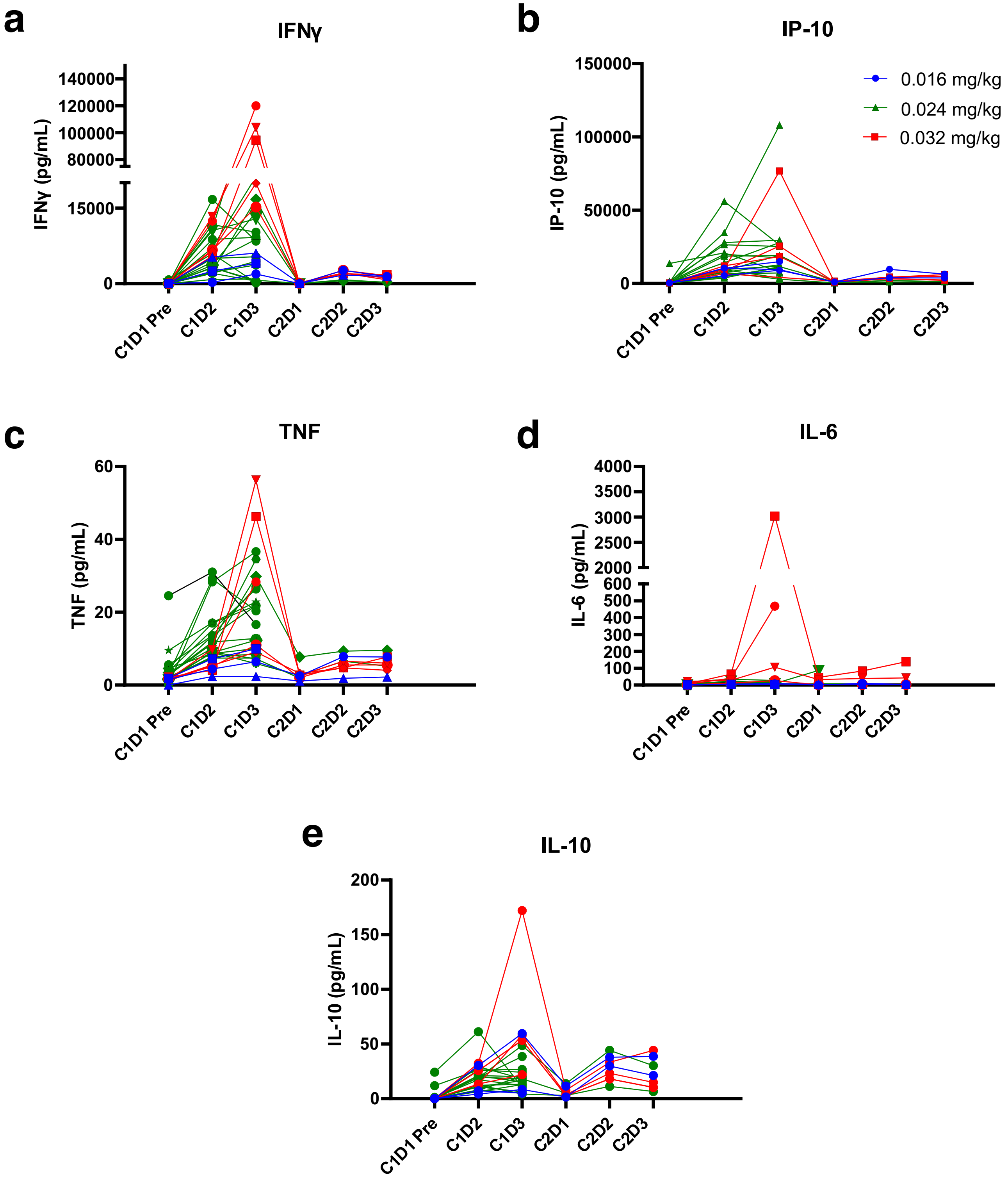



**Legend**: Various cytokines were measured in plasma prior to initiation of WTX-330 treatment (“C1D1 Pre”), 24 and 48 hours after the first dose (C1D2, C1D3), prior to administration of the third dose (C2D1) and 24 and 48 hours after the third dose (C2D2, C2D3). Note that cytokines were not measured in patient samples before and after the second (C1D15) dose. Shown in panels a-e are the values for a subset of relevant cytokines including IFNγ, IP-10 (CXCL10), TNF-α, IL-6 and IL-10.
