## Supplemental Figure 5 for "First-in-human clinical trial of WTX-330, a tumor-activated IL-12 molecule, in patients with advanced solid tumors"

**a**

Correlation of IFN-γ and IP-10 levels
(Cycle 1 Day 3)

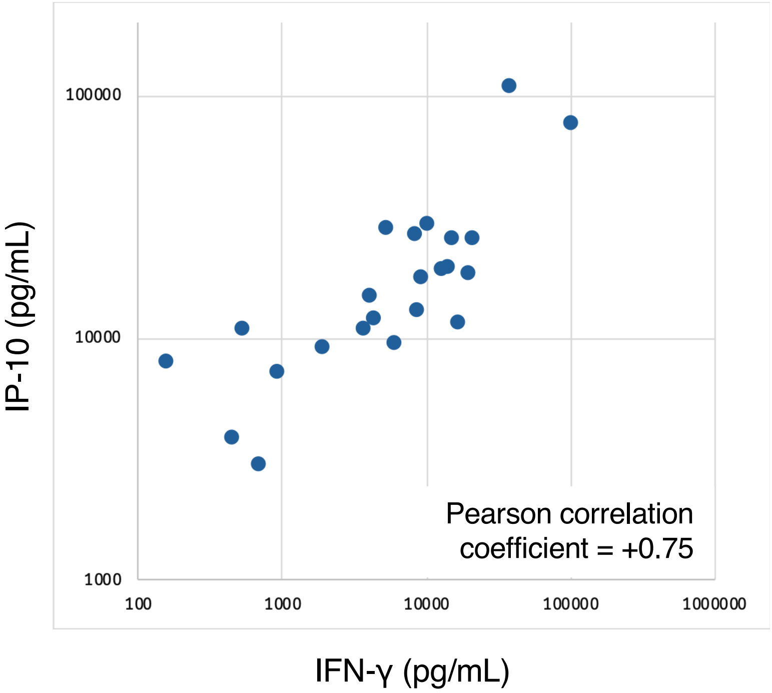


**b**

Correlation of IFN-γ and TNF-α levels
(Cycle 1 Day 3)

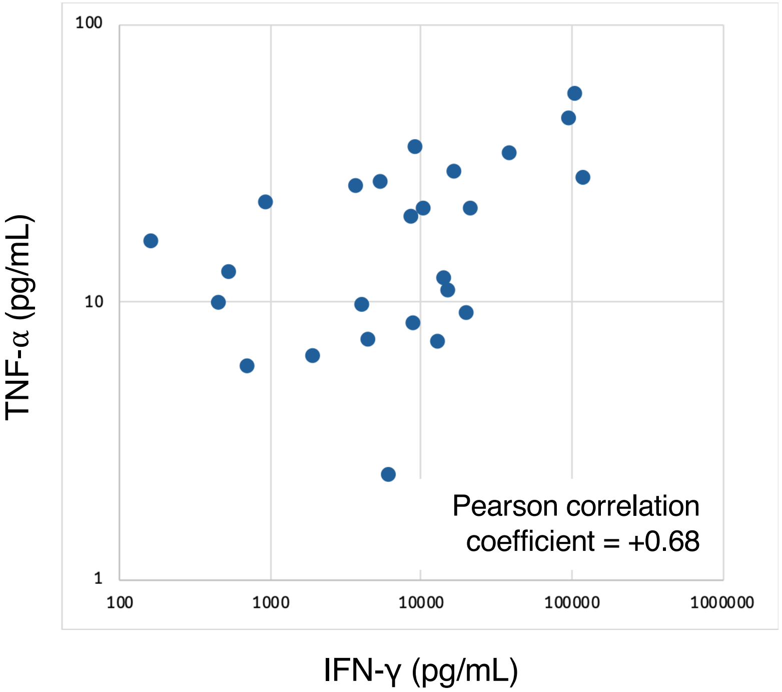


**Legend**: Correlation of levels of IFN-γ with IP-10 (a) and TNF-α (b) in individual patients on Cycle 1 Day 3, ~48 hours after administration of the first dose of WTX-330.
