## Supplementary Table 1 for "First-in-human clinical trial of WTX-330, a tumor-activated IL-12 molecule, in patients with advanced solid tumors"

### Supplementary Table 1: Summary of treatment-emergent adverse events (TEAEs; Safety Analysis Set, N=25)

| | | Dose escalation (n=11) | | Dose expansion (n=14) | | Total (n=25) | |
|---|---|---|---|---|---|---|---|
| **A** | ***Patients with any:*** | **n (%)** | | **n (%)** | | **n (%)** | |
| | **TEAE** | 11 (100) | | 14 (100) | | 25 (100) | |
| | **Grade 3 TEAE** | 8 (72.7) | | 6 (42.9) | | 14 (56.0) | |
| | **Grade 4 TEAE** | 0 | | 2 (14.3) | | 2 (8.0) | |
| | **Grade 5 TEAE** | 0 | | 4 (28.6) | | 4 (16.0) | |
| | **Serious TEAE** | 3 (27.3) | | 11 (78.6) | | 14 (56.0) | |
| | **TEAE leading to treatment modification[#]** | 3 (27.3) | | 5 (35.7) | | 8 (32.0) | |
| | **TEAE leading to treatment withdrawal** | 2 (18.2) | | 2 (14.3) | | 4 (16.0) | |
| **B** | **TEAEs* (PT)** | **All Gr** | **Gr ≥3** | **All Gr** | **Gr ≥3** | **Total** | **Gr ≥3** |
| | Cytokine release syndrome^ | 7 (63.6) | 0 | 9 (64.3) | 0 | 16 (64.0) | 0 |
| | Chills | 5 (45.5) | 0 | 8 (57.1) | 0 | 13 (52.0) | 0 |
| | Fatigue | 7 (63.6) | 1 (9.1) | 6 (42.9) | 2 (14.3) | 13 (52.0) | 3 (12.0) |
| | Pyrexia | 6 (54.5) | 0 | 7 (50.0) | 0 | 13 (52.0) | 0 |
| | ALT increased | 6 (54.5) | 1 (9.1) | 5 (35.7) | 0 | 11 (44.0) | 1 (4.0) |
| | AST increased | 6 (54.5) | 1 (9.1) | 5 (35.7) | 1 (7.1) | 11 (44.0) | 2 (8.0) |
| | Nausea | 7 (63.6) | 0 | 4 (28.6) | 1 (7.1) | 11 (44.0) | 1 (4.0) |
| | Anaemia | 4 (36.4) | 1 (9.1) | 6 (42.9) | 4 (28.6) | 10 (40.0) | 5 (20.0) |
| | Decreased appetite | 2 (18.2) | 0 | 6 (42.9) | 1 (7.1) | 8 (32.0) | 1 (4.0) |
| | Vomiting | 3 (27.3) | 0 | 4 (28.6) | 0 | 7 (28.0) | 0 |
| | Blood bilirubin increased | 2 (18.2) | 0 | 4 (28.6) | 0 | 6 (24.0) | 0 |
| | Hypokalaemia | 1 (9.1) | 0 | 5 (35.7) | 0 | 6 (24.0) | 0 |
| | Hyponatraemia | 2 (18.2) | 1 (9.1) | 4 (28.6) | 0 | 6 (24.0) | 1 (4.0) |
| | Neutrophil count decreased | 5 (45.5) | 2 (18.2) | 1 (7.1) | 1 (7.1) | 6 (24.0) | 3 (12.0) |
| | Constipation | 1 (9.1) | 0 | 4 (28.6) | 0 | 5 (20.0) | 0 |
| | Cough | 2 (18.2) | 0 | 3 (21.4) | 0 | 5 (20.0) | 0 |
| | Diarrhoea | 1 (9.1) | 0 | 4 (28.6) | 1 (7.1) | 5 (20.0) | 1 (4.0) |
| | Headache | 3 (27.3) | 0 | 2 (14.3) | 0 | 5 (20.0) | 0 |
| | Hypertension | 2 (18.2) | 1 (9.1) | 3 (21.4) | 0 | 5 (20.0) | 1 (4.0) |
| | Stomatitis | 2 (18.2) | 0 | 3 (21.4) | 0 | 5 (20.0) | 0 |
| | WBC decreased | 4 (36.4) | 3 (27.3) | 1 (7.1) | 0 | 5 (20.0) | 3 (12.0) |
| | Arthralgia | 2 (18.2) | 0 | 2 (14.3) | 0 | 4 (16.0) | 0 |
| | Blood creatinine increased | 2 (18.2) | 0 | 2 (14.3) | 0 | 4 (16.0) | 0 |
| | Dyspnoea | 2 (18.2) | 0 | 2 (14.3) | 0 | 4 (16.0) | 0 |
| | Hypotension | 3 (27.3) | 0 | 1 (7.1) | 0 | 4 (16.0) | 0 |
| | Lymphocyte count decreased | 3 (27.3) | 3 (27.3) | 1 (7.1) | 1 (7.1) | 4 (16.0) | 4 (16.0) |
| | Platelet count decreased | 3 (27.3) | 0 | 1 (7.1) | 0 | 4 (16.0) | 0 |
| | Sinus tachycardia | 1 (9.1) | 0 | 3 (21.4) | 0 | 4 (16.0) | 0 |
| | Thrombocytopenia | 1 (9.1) | 0 | 3 (21.4) | 1 (7.1) | 4 (16.0) | 1 (4.0) |
| | Abdominal pain | 3 (27.3) | 0 | 0 | 0 | 3 (12.0) | 0 |

| | | | | | | |
|---|---|---|---|---|---|---|
| Asthenia | 0 | 0 | 3 (21.4) | 0 | 3 (12.0) | 0 |
| Back pain | 2 (18.2) | 1 (9.1) | 1 (7.1) | 0 | 3 (12.0) | 1 (4.0) |
| Dehydration | 2 (18.2) | 0 | 1 (7.1) | 0 | 3 (12.0) | 0 |
| Hypoalbuminemia | 0 | 0 | 3 (21.4) | 0 | 3 (12.0) | 0 |
| Mucosal inflammation | 2 (18.2) | 1 (9.1) | 1 (7.1) | 0 | 3 (12.0) | 1 (4.0) |
| Oedema peripheral | 1 (9.1) | 0 | 2 (14.3) | 0 | 3 (12.0) | 0 |
| Acute kidney injury | 0 | 0 | 2 (14.3) | 1 (7.1) | 2 (8.0) | 1 (4.0) |
| Blood alkaline phosphatase increased | 1 (9.1) | 0 | 1 (7.1) | 0 | 2 (8.0) | 0 |
| Bone pain | 2 (18.2) | 0 | 0 | 0 | 2 (8.0) | 0 |
| Confusional state | 1 (9.1) | 0 | 1 (7.1) | 0 | 2 (8.0) | 0 |
| Contusion | 0 | 0 | 2 (14.3) | 0 | 2 (8.0) | 0 |
| Fall | 0 | 0 | 2 (14.3) | 0 | 2 (8.0) | 0 |
| GGT increased | 1 (9.1) | 0 | 1 (7.1) | 0 | 2 (8.0) | 0 |
| Hyperhidrosis | 2 (18.2) | 0 | 0 | 0 | 2 (8.0) | 0 |
| Hypomagnesaemia | 0 | 0 | 2 (14.3) | 0 | 2 (8.0) | 0 |
| Hypophosphataemia | 0 | 0 | 2 (14.3) | 0 | 2 (8.0) | 0 |
| Hypoxia | 1 (9.1) | 0 | 1 (7.1) | 0 | 2 (8.0) | 0 |
| Myalgia | 0 | 0 | 2 (14.3) | 0 | 2 (8.0) | 0 |
| Oropharyngeal pain | 2 (18.2) | 0 | 0 | 0 | 2 (8.0) | 0 |
| Pain in extremity | 2 (18.2) | 0 | 0 | 0 | 2 (8.0) | 0 |
| Respiratory rate increased | 0 | 0 | 2 (14.3) | 0 | 2 (8.0) | 0 |
| Sepsis | 0 | 0 | 2 (14.3) | 2 (14.3) | 2 (8.0) | 2 (8.0) |
| Urinary retention | 1 (9.1) | 0 | 1 (7.1) | 0 | 2 (8.0) | 0 |
| Urinary incontinence | 0 | 0 | 2 (14.3) | 0 | 2 (8.0) | 0 |
| Urinary tract infection | 1 (9.1) | 0 | 1 (7.1) | 1 (7.1) | 2 (8.0) | 1 (4.0) |

Note: Each participant was counted only once in each category. Grading was per National Cancer Institute-Common Terminology Criteria for Adverse Events (NCI-CTCAE) v5.0. Gr = Grade; PT = preferred term. (#) Treatment modification refers to a dose delay, dose interruption, dose reduction or infusion rate reduced. (^) Grading of CRS was per American Society for Transplantation and Cellular Therapy (ASTCT) criteria. (*) Shown are TEAEs occurring in more than one patient (≥8%) in the Safety Analysis Set (N=25), ranked by frequency overall.
