## Supplementary Table 3 for "First-in-human clinical trial of WTX-330, a tumor-activated IL-12 molecule, in patients with advanced solid tumors"

### Supplementary Table 3: WTX-330 PK parameters associated with the first dose

| | Dose level 1<br>(0.016 mg/kg)<br>(n=3)<br>Mean (SD) | Dose level 2<br>(0.024 mg/kg)<br>(n=3)<br>Mean (SD) | Dose level 3<br>(0.032 mg/kg)<br>(n=5)<br>Mean (SD) |
|---|---|---|---|
| **$C_{max}$ (nanomolar)** | 2.78 (1.17) | 4.31 (2.96) | 8.66 (1.78) |
| **$T_{max}$ (hours)** | 2.40 (3.64) | 2.93 (4.56) | 3.26 (1.67) |
| **$T_{1/2}$ (days)** | 2.18 (1.23) | 2.71 (1.00) | 3.35 (1.48) |
| **$AUC_{(0-14d)}$ (nM · days)** | 7.62 (5.06) | 12.0 (8.46) | 17.34 (7.54) |
