## Supplementary Table 4 for "First-in-human clinical trial of WTX-330, a tumor-activated IL-12 molecule, in patients with advanced solid tumors"

**Supplementary Table 4: Free IL-12 PK parameters associated with the first dose**

| | Dose level 1<br>(0.016 mg/kg)<br>(n=3)<br>Mean (SD) | Dose level 2<br>(0.024 mg/kg)<br>(n=3)<br>Mean (SD) | Dose level 3<br>(0.032 mg/kg)<br>(n=5)<br>Mean (SD) |
| --- | --- | --- | --- |
| **$C_{max}$ (nanomolar)** | 0.0247 (0.0119) | 0.0396 (0.0247) | 0.0521 (0.0135) |
| **$T_{max}$ (hours)** | 4.9 (1.47) | 5.23 (2.1) | 6.48 (2.18) |
| **$T_{1/2}$ (days)** | 3.21 (1.33) | 3.26 (1.27) | 2.48 (0.75) |
| **$AUC_{0-14d}$ (nM*day)** | 0.055 (0.0324) | 0.089 (0.0585) | 0.1032 (0.04) |
